# Bounding the investment in HIV treatment innovation: a cost-effectiveness analysis of lenacapavir and antiretroviral therapy scale-up options for accelerating epidemic control in South Africa

**DOI:** 10.64898/2026.12.09.26370084

**Authors:** Gesine Meyer-Rath, Lise Jamieson, Leigh F. Johnson, Jeffrey W. Imai-Eaton

## Abstract

**Introduction:** HIV antiretroviral therapy (ART) scale-up in South Africa has dramatically reduced new infections and deaths, but stalled short of the 95-95-95 targets, with 79% of people living with HIV (PLHIV) on (ART) and 75% virally suppressed (<1000 copies/ml). Twice-yearly injectable lenacapavir (LEN) pre-exposure prophylaxis has renewed hopes of ending HIV, while long-acting ART and new delivery models could improve ART coverage and viral suppression, though likely at higher per-person costs. We estimated the maximum price at which such ART improvements would be equally cost-effective as the government’s planned LEN scale-up (250,000 initiations/year).

**Methods:** Using the Thembisa 5.0 transmission model and a provider-perspective HIV programme cost model, we compared 24 scale-up scenarios: LEN to 1, 2 or 4 million initiations/year; ART coverage to 95% of PLHIV (slow, by 2033; fast, by 2029); and/or increased viral suppression on ART. Outcomes were the year HIV incidence falls below 0.1% (“virtual elimination”) or new infections fall 90% below 2010 levels by 2030, incremental cost (2026 US$, undiscounted) per infection averted and per life-year saved (LYS) over 2027-2046, and the maximum price at which ART improvements equaled the cost-effectiveness of LEN scale-up.

**Results:** Virtual elimination was reached in 2046 at baseline, 2043 with planned LEN, 2035-2041 with LEN scale-up and earliest with ART scale-up (2029-2033). Reducing new infections by 90% by 2030 required both fast attainment of 95% ART coverage plus ≥1 million LEN initiations/year. Planned limited LEN scale-up increased annual cost by 1.1%, at US$4,664 per infection averted and US$2,074 per LYS; incremental cost-effectiveness of LEN worsened 2- to 6-fold when ART coverage improved. ART improvements could cost an additional $296-$829 (based on cost/infection averted) or $1,031-$1,952 (based on cost/LYS) per additional person-year on ART, 1.5-9.7 times the current ART cost of $201, or $308-$1,293 per additional person-year virally suppressed. Expressed per person year on ART (not per additional person year), this threshold price fell to $14-$94.

**Conclusions:** Funders of LEN scale-up should also consider additional investment in innovations that improve ART coverage and viral suppression, even at 1.5-10 times current per-person ART costs if these are targeted to people not on ART or not suppressed.

**Clinical Trial Number:** Not applicable.

## Introduction

After two decades of scale-up, South Africa’s antiretroviral therapy (ART) programme, the world’s largest, reaches more than 6 million people on treatment. This has substantially reduced new HIV infections and AIDS-related deaths [1,2]. Progress has, however, stalled short of the 95-95-95 targets [1]: in 2026, an estimated 79% of people living with HIV (PLHIV) were on ART and 75% were virally suppressed (defined as a viral load <1000 copies/ml [4]) [1]. Attempts to increase ART coverage, most recently through a national campaign to place an additional 1.1 million people on treatment [5], have had limited success. Our recent modelling has shown that the main barrier is finding and re-initiating people who had previously been on ART but disengaged from care, rather than diagnosing and initiating people newly diagnosed with HIV— and supporting all of them to remain on treatment [6].

The introduction of highly efficacious twice-yearly injectable lenacapavir (LEN) as pre-exposure prophylaxis (PrEP) to prevent HIV acquisition [7,8] has renewed hopes of ending HIV as a public health threat. Recently, $29 million of existing Global Fund support to South Africa was reallocated to provide ∼250,000 LEN initiations per year in 2026 and 2027 at a subsidised drug price of $60 per person per year (PPPY). From 2027 onwards, the South African government has committed to take over funding for LEN at around the same scale from domestic resources [9]. At the same time, a range of treatment innovations is on the horizon which could reduce transmission through increasing ART coverage and viral suppression, including long-acting injectable ART regimens [10-12] and person-centred differentiated service delivery models [13]. However, these innovations would likely incur higher per-person costs than the US$201 PPPY spent on ART [14]. For funders such as the South African government and international donors, the relevant question is therefore not only whether LEN is cost-effective, but also whether and at what anticipated cost it would be worth paying for improvements in established interventions that could achieve similar or larger gains. We addressed this question by estimating the highest price for innovations in ART at which reaching ART coverage and viral suppression targets would be as cost-effective as the currently planned investment in LEN by the South African government.

## Methods

### Epidemiological and cost models

We used Thembisa 5.0, a deterministic compartmental model of HIV transmission and the HIV care cascade in South Africa calibrated to national survey, antenatal, ART programme, viral load and mortality data [1]. We linked the model’s outputs to a custom HIV programme cost model that applies average costs to the service volumes projected by Thembisa for all HIV interventions, including HIV testing, ART, oral and long-acting PrEP, prevention of vertical transmission, medical male circumcision, condom distribution, TB prevention and HIV-related inpatient care [14,17]. Scaling up one intervention changes the need for, and cost of, others; for example, infections averted by LEN reduce future ART need [15]. Costs represented the full costs of delivering the service from the provider perspective, in 2026 US dollars (ZAR 16.52 = US$1), undiscounted, over a 20-year time horizon (2027-2046) [15]. The average ART cost was US$201 PPPY in the baseline scenario, and the cost of LEN was US$103 PPPY (Table S2).

### Scenarios

The baseline scenario assumed current trajectories of ART coverage (rising from 79% of PLHIV in 2026 to 86% in 2046) and viral suppression (75% to 82% of PLHIV), continued oral PrEP, and LEN provision limited to the current Global Fund allocation in 2026 and 2027. Against this baseline, we modelled the planned government-funded LEN scale-up beyond 2027 (approximately 250,000 initiations per year) and more ambitious LEN scale-ups to 1, 2 or 4 million initiations per year by 2031. We combined LEN scale-up levels with five scenarios testing maximal ART improvements: an increase in ART coverage to approximately 95% of PLHIV through increasing ART initiation, reached either by 2033 (“slow”) or by 2029 (“fast”); an increase in HIV viral load suppression (VLS) among people on ART from 94% to 99% from 2028 without changes in ART coverage; and the combination of this increase in viral suppression with slow or fast ART scale-up, which resulted in 95-96% of all PLHIV being on ART and virally suppressed. This resulted in 24 scenarios in addition to baseline (Table S1).

### Outcomes and threshold analysis

We report the year in which HIV incidence in the total population falls below 0.1% per year (“virtual elimination”) [18], the year in which annual new infections fall 90% below their 2010 level (“ending AIDS as a public health threat”) [3], and the incremental cost-effectiveness ratio (ICER) of each scenario relative to baseline, in terms of incremental cost per HIV infection averted and per life-year saved (LYS).

ART improvements were modelled as the outcome of unspecified future innovations and costed at current ART unit costs, to allow us to estimate the additional cost of these innovations as part of our threshold analysis. For each ART scenario without additional LEN, we calculated the additional budget (B) that could be spent on achieving it before its ICER reached that of the planned LEN scale-up, as B = ICER(LEN) × E − ΔC, where E and ΔC are the infections averted (or LYS) and the incremental cost of the HIV programme in the ART scenario over baseline. We then divided B by 1) additional person-years on ART, 2) additional person-years of viral suppression (<1000 copies/ml) or 3) all person-years on ART, over current trajectories.

### Results Epidemiological impact

In the baseline scenario of continuing current testing, treatment, and prevention interventions, 2.0 million new HIV infections occur between 2027 and 2046, and virtual elimination is reached in 2046 (Table 1). The planned government-funded LEN scale-up averts 98,000 infections and advances virtual elimination to 2043. LEN scale-up alone advances it further to between 2041 (1 million LEN initiations/year) and 2035 (4 million LEN initiations/year), whereas ART coverage scale-up achieves it between 2033 (slow scale-up without viral suppression gains) and 2029 (fast scale-up with viral suppression gains; Figure 1A). Improving viral suppression without increasing ART coverage was estimated to have a similar effect to scaling LEN up to 1 million initiations per year (virtual elimination in 2041). Increasing ART coverage alone raises viral suppression to 91-92% of PLHIV by 2035, compared with 80.5% at baseline; adding improved suppression among people on ART raises it to 95-96% (Figure 1B).

**Table 1.** Epidemiological impact, incremental cost and cost-effectiveness of LEN and ART scale-up scenarios relative to baseline, South Africa, 2027-2046 [2026 USD].

| **Scenario (LEN initiations/year)** | **Elimination (year)** | **90% reduction (year)** | **Incr. cost (US\$ bn)<sup>1</sup>** | **Infections averted (000s)** | **US\$ per infection averted** | **LYS (000s)** | **US\$ per LYS** |
|---|---|---|---|---|---|---|---|
| **Current ART and VLS trajectories** |  |  |  |  |  |  |  |
| Baseline | 2046 | >2054 | Ref. | Ref. | - | Ref. | - |
| Planned LEN (250,000) | 2043 | >2054 | 0.46 | 98 | 4,664 | 221 | 2,074 |
| LEN 1 million | 2041 | >2054 | 1.36 | 265 | 5,134 | 647 | 2,104 |
| LEN 2 million | 2038 | 2053 | 2.88 | 433 | 6,644 | 1,075 | 2,677 |
| LEN 4 million | 2035 | 2047 | 5.99 | 655 | 9,153 | 1,659 | 3,613 |
| **ART slow (≈95% coverage by 2033)** |  |  |  |  |  |  |  |
| No additional LEN | 2033 | 2040 | 1.25 | 853 | 1,463 | 5,193 | 240 |
| LEN 1 million | 2032 | 2037 | 2.93 | 987 | 2,964 | 5,411 | 541 |
| LEN 2 million | 2031 | 2035 | 4.61 | 1,076 | 4,279 | 5,558 | 829 |
| LEN 4 million | 2031 | 2033 | 7.89 | 1,198 | 6,586 | 5,761 | 1,370 |
| **ART fast (≈95% coverage by 2029)** |  |  |  |  |  |  |  |
| No additional LEN | 2031 | 2040 | 1.12 | 1,004 | 1,117 | 6,132 | 183 |
| LEN 1 million | 2030 | 2036 | 2.85 | 1,128 | 2,528 | 6,327 | 451 |
| LEN 2 million | 2030 | 2033 | 4.56 | 1,210 | 3,771 | 6,457 | 706 |
| LEN 4 million | 2029 | 2032 | 7.89 | 1,320 | 5,977 | 6,630 | 1,190 |
| **VLS only (99% of people on ART suppressed; ART coverage unchanged)** |  |  |  |  |  |  |  |
| No additional LEN | 2041 | >2054 | −0.47 | 305 | CS | 781 | CS |
| LEN 1 million | 2037 | 2052 | 0.98 | 538 | 1,829 | 1,355 | 726 |
| LEN 2 million | 2034 | 2047 | 2.56 | 682 | 3,755 | 1,730 | 1,481 |
| LEN 4 million | 2032 | 2039 | 5.75 | 874 | 6,582 | 2,240 | 2,567 |
| **ART slow + VLS** |  |  |  |  |  |  |  |
| No additional LEN | 2031 | 2034 | 0.65 | 1,168 | 560 | 5,700 | 115 |
| LEN 1 million | 2030 | 2033 | 2.45 | 1,266 | 1,933 | 5,866 | 417 |
| LEN 2 million | 2030 | 2032 | 4.19 | 1,336 | 3,136 | 5,980 | 701 |
| LEN 4 million | 2030 | 2031 | 7.55 | 1,428 | 5,290 | 6,131 | 1,232 |
| **ART fast + VLS** |  |  |  |  |  |  |  |
| No additional LEN | 2029 | 2031 | 0.52 | 1,318 | 396 | 6,642 | 79 |
| LEN 1 million | 2029 | 2030 | 2.36 | 1,406 | 1,682 | 6,784 | 348 |
| LEN 2 million | 2029 | 2030 | 4.13 | 1,468 | 2,816 | 6,880 | 601 |
| LEN 4 million | 2029 | 2030 | 7.54 | 1,549 | 4,870 | 7,000 | 1,078 |

Abbreviations: ART, antiretroviral therapy; LEN, lenacapavir; LYS, life-years saved; VLS, viral suppression. Elimination: first year in which HIV incidence in the total population is below 0.1% (“virtual elimination”). 90% reduction: first year in which annual new infections are 90% below their 2010 level (“ending AIDS as a public health threat”); >2054, not reached by the end of the model projection. CS, cost-saving (lower cost and better outcomes than baseline). Incr., incremental.

**Figure 1.**
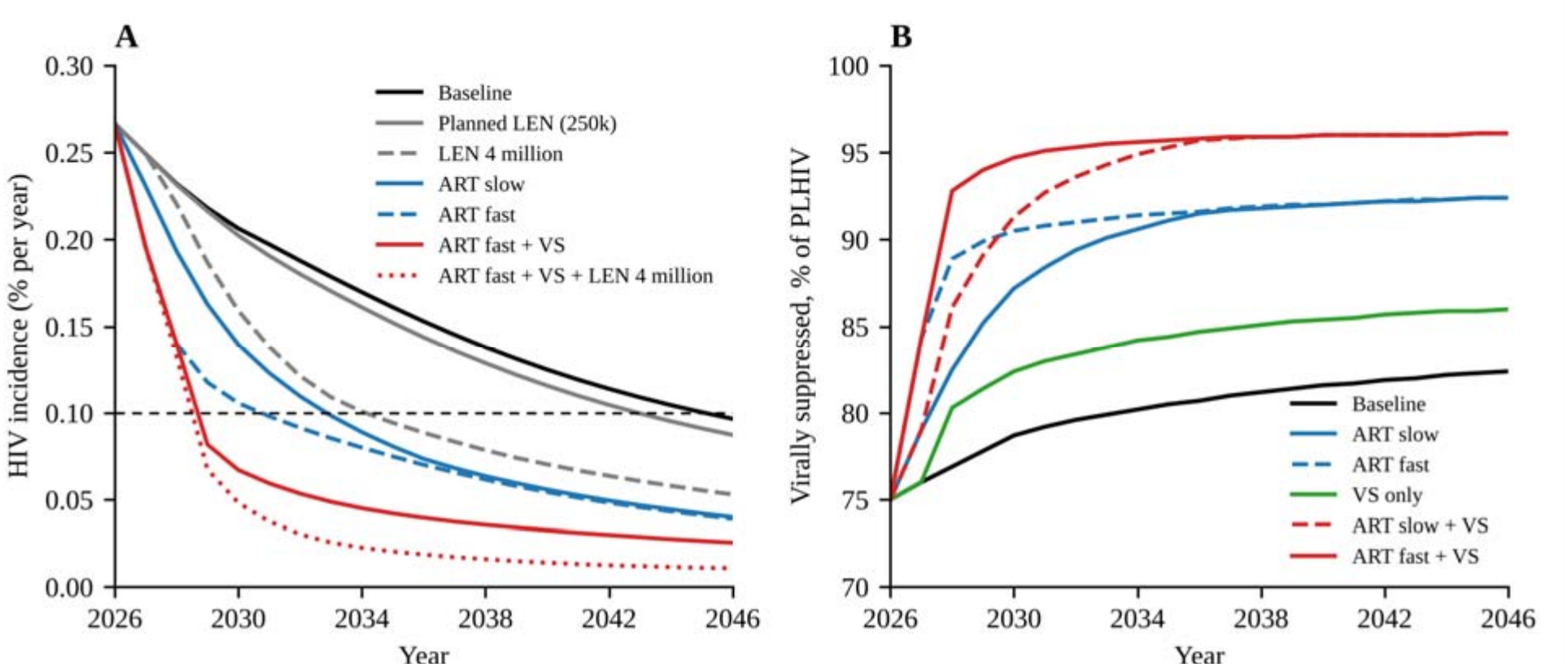
HIV incidence (A) and viral suppression (<1000 copies/ml) among all people living with HIV (B) in selected scenarios, South Africa, 2026-2046.

The “ending AIDS as a public health threat” target of a 90% reduction in new infections was estimated to be reached by 2030 only when fast ART coverage and viral suppression gains are combined with at least 1 million LEN initiations per year (Table 1).

### Cost-effectiveness

The total cost of the HIV programme at baseline was estimated at US$41.8 billion over 20 years. The planned limited LEN scale-up increases annual programme cost by US$0.46 billion (1.1%), at an ICER of US$4,664 per infection averted and US$2,074 per LYS. Further LEN scale-up to between 1m and 4m initiations per year is progressively less cost-effective, with ICERs of US$5,134-9,153 per infection averted and US$2,104-3,613 per LYS. If ART coverage could be increased at current ART per-person annual costs, expanded ART scenarios had considerably lower ICERs (US$396-1,463 per infection averted and US$79-240 per LYS), and improving viral suppression alone (at no additional cost) was cost-saving. Increasing LEN in scenarios with ART improvements is less good value, as the marginal cost-effectiveness of LEN declines with every improvement in ART. Across all ART scenarios with increased ART coverage, the marginal ICER of LEN is 2.3 to 6.2 times higher than without ART improvements (Table S3).

### Maximum acceptable price of ART improvements

To be equally cost-effective as the planned LEN scale-up (250,000 initiations per year), ART improvements could cost between an additional US$296 (based on ICER per infection averted) and an additional US$1,031 (based on ICER per LYS) per additional person-year on ART for slow ART scale-up without viral suppression gains, rising to US$829 and US$1,952, respectively, for fast scale-up with viral suppression gains (Table 2). This is 1.5-9.7 times the current average ART cost of US$201 per person-year. Expressed per additional person-year of viral suppression (<1000 copies/ml), the maximum additional price ranges from US$308 to US$1,293 across scenarios with increased ART coverage, and is US$516-570 for improvements in viral suppression alone. If spread across all person-years on ART in each scenario, the maximum additional price falls to US$14-40 (based on infections averted) and US$16-94 (based on LYS) per person-year on ART, or 7-47% of current ART costs.

**Table 2.** Maximum additional price of ART improvements at which they are as cost-effective as the planned LEN scale-up (250,000 initiations/year) [2026 USD].

| **ART scenario** | **Per additional person-year on ART** |  | **Per additional person-year virally suppressed\*** |  | **Per person-year on ART, spread across all people on ART** |  |
|  | **Infections averted basis** | **LYS basis** | **Infections averted basis** | **LYS basis** | **Infections averted basis** | **LYS basis** |
|---|---|---|---|---|---|---|
| ART slow | 296 | 1,031 | 308 | 1,073 | 19 | 66 |
| ART fast | 382 | 1,245 | 397 | 1,293 | 25 | 81 |
| VLS only | n/a | n/a | 516 | 570 | 14 | 160 |
| ART slow + VLS | 709 | 1,651 | 414 | 965 | 34 | 79 |
| ART fast + VLS | 829 | 1,952 | 487 | 1,146 | 40 | 94 |

Abbreviations: ART, antiretroviral therapy; LEN, lenacapavir; LYS, life-years saved; VLS, viral suppression; n/a, not applicable (ART person-years decline as fewer infections occur). \*Viral load <1000 copies/ml, among all PLHIV.

Dashed line in panel A: virtual elimination threshold of 0.1% incidence per year. ART, antiretroviral therapy; LEN, lenacapavir; VS, viral suppression.

## Discussion

Our analysis suggests that it would be worth spending considerably more per person reached for improvements in ART coverage and viral suppression than South Africa currently spends on ART—up to 1.5-9.7 times the current per-person cost—before they become less cost-effective than the LEN scale-up the government has already committed to. This provides a numeric bound on the investment that national, foreign and philanthropic funders could justify in treatment innovations, such as long-acting ART, re-engagement interventions and differentiated service delivery, alongside LEN scale-up.

The bound depends strongly on who is reached by such an innovation. Where a more expensive intervention replaces standard ART for everyone on treatment, as might happen with novel retention interventions, the same budget is spread across all person-years on ART, and the acceptable additional cost falls to US$14-94 per person-year. This means that innovations aimed at all clients on ART, such as long-acting ART regimens, are most useful when their price approaches that of oral ART. If a more expensive intervention targets those currently not (or no longer) on ART or those virally unsuppressed, multiples of the current average ART cost are acceptable: Highly targeted to those who would otherwise not be virally suppressed without intervention, ART improvements could cost an additional $296-$829 (based on cost/infection averted) or $1,031-$1,952 (based on cost/LYS) per additional person-year on ART, 1.5-9.7 times the current ART cost of $201, or $308-$1,293 per additional person-year virally suppressed. Moreover, consistent with our earlier work on the South African Investment Cases [15], interventions interact strongly: Once ART coverage and viral suppression are improved, each additional LEN user averts fewer infections, and the marginal ICER of LEN rises up to six-fold. Similarly, LEN scale-up reduces the value of ART improvements.

Our analysis has several limitations. Firstly, we do not know what or when interventions will become available that will enable attainment of 95% ART coverage or 95% viral load suppression; we modelled assuming potential introduction in 2027, but delays to future introduction would diminish the value relative to scaling-up proven interventions now. Our ART scenarios therefore represent upper bounds on the value of innovations currently under development. Secondly, LEN scale-up to several million initiations per year goes far beyond current procurement plans, and neither this scale-up nor that of ART innovations might be affordable in a situation of flat-lining domestic and diminishing international HIV funding [19]. Thirdly, we assumed constant unit costs for LEN, while reaching higher coverage will likely cost more per person covered, to an unknown extent, and its value is highly dependent on the presence and quality of self-targetting. Finally, the acceptable price for ART improvements relative to LEN or other primary prevention is likely to rise as HIV incidence declines further, and to be higher in settings with lower incidence, since LEN becomes less cost-effective as incidence falls.

Ultimately, it is imperative to recall that cost-effectiveness is merely one consideration in choosing between more LEN and better ART. Both are needed, neither may work as well in practice as models predict, and agency over one’s own prevention choices is paramount. However, the willingness to invest in one can inform the willingness to invest, alternatively or— better still— additionally, in the other, and supply a numeric bound on that investment.

## Conclusions

Funders of LEN scale-up in the world’s largest HIV epidemic should consider additional investment in innovations and delivery models that improve ART coverage and viral suppression, even at incremental costs of 1.5-9.7 times current per-person ART costs, if targeted to people who are currently not on treatment or not suppressed, or about $14-94 more per person year on ART for untargeted interventions such as long-acting ART.

## Data Availability

The Thembisa model is publicly available from www.thembisa.org. Scenario outputs and the cost model are available from the corresponding author on reasonable request.

## Acknowledgements

This work was supported by the Gates Foundation INV-063625, “Modeling to support HIV and TB policy in SA” (Project Linganisa). The conclusions and opinions expressed in this work are those of the authors alone and shall not be attributed to the Foundation. Under the grant conditions of the Foundation, a Creative Commons Attribution 4.0 License has already been assigned to the Author Accepted Manuscript version that might arise from this submission.

## Supporting Information

File S1. Supporting Information (Word document). Table S1: Scenario definitions, LEN initiations, ART coverage and viral suppression (<1000 copies/ml) by scenario. Table S2: Unit costs used in the analysis. Table S3: Marginal cost-effectiveness of LEN scale-up by ART scenario. Table S4: Sensitivity of the maximum additional price of ART improvements to viral suppression definition.

## List of abbreviations

ART: antiretroviral therapy
ICER: incremental cost-effectiveness ratio
LEN: lenacapavir
LYS: life-years saved
PLHIV: people living with HIV
PrEP: pre-exposure prophylaxis
VLS: viral suppression.

## Footnotes

1 incremental cost of HIV programme with ART cost per person assumed constant

