## Supplementary Information for "Bounding the investment in HIV treatment innovation: a cost-effectiveness analysis of lenacapavir and antiretroviral therapy scale-up options for accelerating epidemic control in South Africa"


Gesine Meyer-Rath, Lise Jamieson, Leigh F. Johnson, Jeffrey W. Imai-Eaton


#### S1. Additional methods

Epidemiological outputs (new HIV infections, life-years lost to AIDS, number of people on ART, ART coverage and viral suppression among all people living with HIV) were taken from Thembisa 5.0 for each scenario for the years 2026–2046. Viral suppression was defined as a viral load <1000 copies/ml among all PLHIV throughout. The number of person-years virally suppressed in each year was calculated as the number of PLHIV multiplied by the proportion of PLHIV with a viral load <1000 copies/ml, and summed over 2027–2046.

The cost model multiplies the projected number of people receiving each HIV service by its unit cost (Table S2) and includes HIV-related inpatient care, so that the cost consequences of infections averted and of changes in disease progression are captured. The average annual ART cost per person (US$201) was calculated as a weighted average of the adult first-line first-year (5%), first-line follow-up (92%) and second-line (3%) unit costs. The ART improvement scenarios did not include any additional cost for the interventions needed to achieve them; people additionally on ART incurred the standard ART unit costs. All costs were converted at ZAR 16.52 per US$.

The maximum additional price of ART improvements was calculated as follows. For an ART scenario $s$ without additional LEN, with incremental cost $\Delta C(s)$ and effect $E(s)$ (infections averted or life-years saved) relative to baseline, the additional budget at which its ICER equals that of the planned LEN scale-up is $B(s) = ICER(LEN) \times E(s) - \Delta C(s)$. $B(s)$ was divided by (i) the additional person-years on ART, (ii) the additional person-years virally suppressed, both relative to the planned LEN scenario (current ART and viral suppression trajectories), and (iii) all person-years on ART in scenario $s$, over 2027–2046. Table S4 shows the sensitivity of these results to using baseline instead of planned LEN as the comparator for additional person-years, and to defining viral suppression as <400 copies/ml among people on ART.

### Table S1. Scenario definitions: LEN initiations, ART coverage and viral suppression (<1000 copies/ml) among all PLHIV, by scenario

| Scenario (LEN initiations/year) | LEN initiations, 2031 (millions) | ART coverage, % of PLHIV | | | Viral suppression <1000 copies/ml, % of PLHIV | | |
|---|---|---|---|---|---|---|---|
| | | **2030** | **2035** | **2046** | **2030** | **2035** | **2046** |
| **Current ART and VS trajectories** | | | | | | | |
| Baseline | 0.00 | 82.5 | 84.1 | 85.8 | 78.7 | 80.5 | 82.4 |
| Planned LEN (250,000) | 0.25 | 82.5 | 84.3 | 86.1 | 78.7 | 80.7 | 82.7 |
| LEN 1 million | 1.01 | 82.6 | 84.7 | 86.5 | 78.8 | 81.0 | 83.1 |
| LEN 2 million | 1.99 | 82.7 | 85.1 | 86.8 | 78.9 | 81.4 | 83.5 |
| LEN 4 million | 3.92 | 82.9 | 85.6 | 87.3 | 79.1 | 82.0 | 83.9 |
| **ART slow (≈95% coverage by 2033)** | | | | | | | |
| No additional LEN | 0.00 | 91.4 | 95.2 | 96.1 | 87.2 | 91.1 | 92.4 |
| LEN 1 million | 1.06 | 91.5 | 95.4 | 96.3 | 87.3 | 91.3 | 92.6 |
| LEN 2 million | 2.08 | 91.6 | 95.6 | 96.4 | 87.4 | 91.5 | 92.7 |
| LEN 4 million | 4.05 | 91.7 | 95.8 | 96.5 | 87.5 | 91.7 | 92.8 |
| **ART fast (≈95% coverage by 2029)** | | | | | | | |
| No additional LEN | 0.00 | 94.8 | 95.6 | 96.1 | 90.5 | 91.5 | 92.4 |
| LEN 1 million | 1.11 | 94.9 | 95.8 | 96.3 | 90.5 | 91.7 | 92.6 |
| LEN 2 million | 2.15 | 94.9 | 96.0 | 96.4 | 90.6 | 91.9 | 92.7 |
| LEN 4 million | 4.16 | 95.0 | 96.1 | 96.6 | 90.7 | 92.0 | 92.9 |
| **VS only (99% of people on ART suppressed from 2028; ART coverage unchanged)** | | | | | | | |
| No additional LEN | 0.00 | 82.8 | 84.8 | 86.4 | 82.4 | 84.4 | 86.0 |
| LEN 1 million | 1.02 | 82.9 | 85.4 | 87.0 | 82.5 | 85.0 | 86.7 |
| LEN 2 million | 2.01 | 83.0 | 85.7 | 87.4 | 82.6 | 85.3 | 87.0 |
| LEN 4 million | 3.94 | 83.2 | 86.2 | 87.8 | 82.8 | 85.8 | 87.4 |
| **ART slow + VS** | | | | | | | |
| No additional LEN | 0.00 | 91.7 | 95.8 | 96.5 | 91.3 | 95.3 | 96.1 |
| LEN 1 million | 1.08 | 91.8 | 96.0 | 9665 | 91.4 | 95.5 | 96.2 |
| LEN 2 million | 2.11 | 91.9 | 96.1 | 96.7 | 91.5 | 95.6 | 96.3 |
| LEN 4 million | 4.08 | 92.0 | 96.2 | 96.8 | 91.6 | 95.8 | 96.5 |
| **ART fast + VS** | | | | | | | |
| No additional LEN | 0.00 | 95.2 | 96.2 | 96.5 | 94.7 | 95.7 | 96.1 |
| LEN 1 million | 1.13 | 95.2 | 96.3 | 96.6 | 94.8 | 95.9 | 96.2 |
| LEN 2 million | 2.19 | 95.3 | 96.4 | 96.7 | 94.8 | 96.0 | 96.3 |
| LEN 4 million | 4.20 | 95.4 | 96.6 | 96.8 | 94.9 | 96.1 | 96.5 |

In 2026, ART coverage was 78.8% and viral suppression (<1000 copies/ml) 75.0% of PLHIV in all scenarios. Under baseline, LEN initiations (241,000 in 2026) taper to zero by 2031. ART, antiretroviral therapy; LEN, lenacapavir; PLHIV, people living with HIV; VS, viral suppression.

#### Table S2. Average service costs used in the analysis (per person-year unless stated)

| Service | 2026 ZAR | 2026 US$ |
| --- | --- | --- |
| **Antiretroviral therapy** | | |
| Adult first-line ART, first year | 5,347 | 324 |
| Adult first-line ART, follow-up | 3,181 | 193 |
| Adult second-line ART, follow-up | 4,052 | 245 |
| Weighted average adult ART cost* | 3,315 | 201 |
| **Pre-exposure prophylaxis** | | |
| Lenacapavir PrEP, female sex workers | 1,719 | 104 |
| Lenacapavir PrEP, other women | 1,699 | 103 |
| Lenacapavir PrEP, men who have sex with men | 1,684 | 102 |
| Lenacapavir PrEP, other men | 1,689 | 102 |
| Oral PrEP, female sex workers – average duration 3 months | 1,092 | 66 |
| Oral PrEP, other women – average duration 3 months | 1,072 | 65 |
| Oral PrEP, men – average duration 3 months | 1,068 | 65 |
| Oral PrEP, men who have sex with men – average duration 6 months | 1,328 | 80 |

*Weighted 5% first-line first year, 92% first-line follow-up, 3% second-line. Average service costs include drugs, laboratory tests, personnel and overheads, as well as demand creation costs for oral PrEP and lenacapavir. Full unit costs for all other HIV services are available from the authors. ZAR 16.52 = US$1. ART, antiretroviral therapy; PrEP, pre-exposure prophylaxis.

#### Table S3. Incremental cost-effectiveness of LEN scale-up by ART scenario, 2027–2046

| LEN scale-up (initiations/year), by ART scenario | Incremental cost (US$ bn) | Infections averted (000s) | US$ per infection averted | LYS (000s) | US$ per LYS |
| --- | --- | --- | --- | --- | --- |
| **Current ART and VS trajectories** | | | | | |
| LEN 1 million | 1.36 | 265 | 5,134 | 647 | 2,104 |
| LEN 2 million | 2.88 | 433 | 6,644 | 1,075 | 2,677 |
| LEN 4 million | 5.99 | 655 | 9,153 | 1,659 | 3,613 |
| **ART slow** | | | | | |
| LEN 1 million | 1.68 | 134 | 12,506 | 218 | 7,704 |
| LEN 2 million | 3.36 | 223 | 15,035 | 366 | 9,184 |
| LEN 4 million | 6.64 | 345 | 19,238 | 568 | 11,692 |
| **ART fast** | | | | | |
| LEN 1 million | 1.73 | 124 | 13,998 | 195 | 8,861 |
| LEN 2 million | 3.44 | 205 | 16,755 | 325 | 10,574 |
| LEN 4 million | 6.77 | 316 | 21,433 | 498 | 13,593 |
| **VS only** | | | | | |
| LEN 1 million | 1.45 | 233 | 6,233 | 575 | 2,529 |
| LEN 2 million | 3.03 | 378 | 8,030 | 950 | 3,192 |
| LEN 4 million | 6.22 | 569 | 10,929 | 1,459 | 4,263 |
| **ART slow + VS** | | | | | |
| LEN 1 million | 1.79 | 99 | 18,203 | 165 | 10,843 |
| LEN 2 million | 3.54 | 168 | 21,050 | 279 | 12,658 |
| LEN 4 million | 6.90 | 260 | 26,548 | 430 | 16,025 |
| **ART fast + VS** | | | | | |
| LEN 1 million | 1.84 | 87 | 21,107 | 141 | 13,049 |
| LEN 2 million | 3.61 | 150 | 24,112 | 237 | 15,236 |
| LEN 4 million | 7.02 | 230 | 30,482 | 357 | 19,656 |

Incremental costs and effects of each LEN scale-up level relative to the same ART scenario without additional LEN (for current ART and VS trajectories, relative to baseline). Costs in 2026 US$, undiscounted. ART, antiretroviral therapy; LEN, lenacapavir; LYS, life-years saved; VS, viral suppression.

#### Table S4. Sensitivity of the maximum additional price of ART improvements [2026 US$] to the comparator for additional person-years and the definition of viral suppression

| ART scenario | Per additional person-year on ART | | Per additional person-year VS <1000 copies/ml, all PLHIV (main analysis) | | Per additional person-year VS <400 copies/ml, on ART | |
|---|---|---|---|---|---|---|
| | **Infections averted basis** | **LYS basis** | **Infections averted basis** | **LYS basis** | **Infections averted basis** | **LYS basis** |
| **Additional person-years relative to planned LEN** | | | | | | |
| ART slow | 296 | 1,031 | 308 | 1,073 | 310 | 1,082 |
| ART fast | 382 | 1,245 | 397 | 1,293 | 400 | 1,303 |
| VS only | n/a | n/a | 516 | 570 | 384 | 424 |
| ART slow + VS | 709 | 1,651 | 414 | 965 | 374 | 871 |
| ART fast + VS | 829 | 1,952 | 487 | 1,146 | 439 | 1,033 |

n/a, not applicable (person-years on ART decline as fewer infections occur). ART, antiretroviral therapy; LEN, lenacapavir; LYS, life-years saved; PLHIV, people living with HIV; VS, viral suppression.
